# Fine-tuned local medical large language models for extracting clinically relevant features in pancreatic cyst management

**DOI:** 10.64898/2026.12.02.26369540

**Authors:** Jiayang Zhong, Kanika Sehgal, Kyle Hickey, James Farrell, Stephen Robinson, Aziza Mohammad, Tatsunori Satoh, Manik Aggarwal, Krystal Mills, Vinay Chandrasekhara, Shounak Majumder, Dennis Shung, John Onofrey

## Abstract

Pancreatic cysts carry heterogeneous malignancy risk, and features driving risk and management decisions are often buried in unstructured radiology narratives. Due to the high prevalence of pancreas cysts in the general population, manual curation of these features for large-scale studies is labor-intensive. Locally deployable large language models (LLMs) can automate structured feature extraction while keeping protected health information on premises. We assembled 3,419 physician-annotated radiology reports from 2,618 patients from one center and, using a single prompt to create a structured record, evaluated four local LLMs (Llama-3.1-8B, MedLlama-8B, MedGemma-1.5-4B, MedGemma-27B) under in-context prompting and after parameter-efficient fine-tuning on 1% and 10% labeled patient fractions. On an internally held-out test set of 3,085 reports, fine-tuning improved extraction over prompting: MedGemma-27B fine-tuned on 10% of the data had the highest accuracy of extracted cyst size compared to few-shot prompting (95.6% vs. 90.2%; P < 0.001). We independently replicated the workflow at a second center using 889 held-out reports. Locally fine-tuned MedGemma-27B achieved 85.2% cyst-size extraction accuracy using the 10% labeling budget, compared with 43.8% for zero-shot MedGemma-1.5-4B (P < 0.001). These results suggest that fine-tuned local open-weight medical LLM pipelines may offer accurate, label-efficient, privacy-preserving extraction of pancreatic cyst size.

**Author Summary:** Doctors use the size and other features of pancreatic cysts to decide who may need closer follow-up. These details are usually written in radiology reports, which can take considerable time to review by hand. We tested whether language models running on hospital computers could pull these details from reports while keeping patient information within each institution. We compared simply giving the models instructions with giving them additional training using reports that clinicians had already reviewed. We repeated the workflow at a second hospital using reports reviewed there.

Additional training improved cyst-size extraction at both hospitals. At Center 1, the best model matched the recorded size in about 96% of test reports with a recorded measurement after training on reports from about one in ten patients. The models still struggled with some less common findings. This approach could help health systems build registries from existing reports and study how cyst features change over time. Further work is needed to find out whether those data improve risk prediction or follow-up decisions.

## Introduction

Pancreatic cancer is the third leading cause of cancer death in the United States, with poor five-year survival largely driven by late diagnosis [1]. As the population ages and cross-sectional imaging is used more widely, clinicians increasingly encounter incidentally detected, asymptomatic pancreatic cysts, often in up to 40% of the general population. Although most cysts are indolent, a meaningful minority—including mucinous cystic neoplasms, intraductal papillary mucinous neoplasms, and solid pseudopapillary tumors—can progress to malignancy. Established guidelines therefore tie important surveillance and intervention decisions to specific “worrisome” features, such as a cyst diameter ≥3 cm, thickened or enhancing cyst walls, enhancing mural nodules, main pancreatic duct dilatation, an abrupt duct caliber change with distal atrophy, and suspicious lymphadenopathy. Reliable identification of these features is essential to direct closer follow-up to the patients most likely to benefit [2-7].

In routine practice, these features are documented in free-text radiology reports (the most common type of report) that are heterogeneous in structure, terminology, and completeness. Manually reviewing such reports to assemble structured cohorts for surveillance or research is slow, costly, and difficult to scale across a health system. Natural language processing and, more recently, large language models (LLMs) offer a route to automate the transformation of narrative reports into structured data. LLMs have demonstrated zero- and few-shot clinical information extraction capabilities [8], including applications that transform narrative radiology reports into structured representations [9-11]. However, the most capable proprietary systems are typically accessed through external application programming interfaces, raising concerns about cost, governance, reproducibility, and patient privacy when protected health information is processed at scale.

Automated analysis of pancreatic cyst reports has similarly progressed from conventional natural language processing to LLM-based approaches. Earlier work combined rule-based identification with a question-answering model to identify pancreatic cystic lesions and extract the largest reported measurement from a single-institution radiology archive [12]. More recent studies have used GPT-4o to extract pancreatic cyst features and generate guideline-based follow-up recommendations [13], or have fine-tuned general-purpose open-weight LLaMA and DeepSeek models using GPT-4o-generated chain-of-thought supervision to extract features and assign risk categories from full reports [14], and hybrid approaches combining LLM-based feature extraction with rule-based lesion matching have enabled longitudinal tracking of pancreatic cysts across serial reports [15]. These studies establish the feasibility of automated pancreatic cyst phenotyping, but important deployment questions remain.

Most evaluations have been conducted at a single institution, with several workflows that depend exclusively on proprietary models or proprietary-model-generated training labels. These limit the generalizability and dissemination of pipelines across other centers, and also make it difficult to ensure that the same version is deployed with similar performance characteristics.

Furthermore, medically fine-tuned open-weight LLMs have not been systematically compared to this task and may provide additional domain-specific pretraining that can improve downstream performance. Open-weight LLMs that can be deployed entirely on-premises mitigate privacy and governance concerns by keeping protected health information within the institution while providing control over model versioning, decoding, and infrastructure. Medically adapted variants—such as MedLlama and MedGemma—combine open weights with pretraining on biomedical and clinical text and are attractive candidates for radiology-report extraction [16, 17]. Health-system-scale studies further show that model capacity, prompt burden, and query design materially affect extraction reliability and cost [18].

We evaluated general-purpose and medically adapted, locally deployable LLMs for extracting pancreatic cyst features from radiology reports using a single prompt that returns all target features in one structured record [16, 17, 19, 20]. Using physician-annotated reports, we compared in-context prompting with task-specific fine-tuning at labeling budgets corresponding to approximately 1% and 10% of each institution’s full patient cohort.

Our primary outcome is the extraction accuracy of pancreatic cyst size, which is a key factor in assessing risk for malignancy. As secondary outcomes, we also extract the full set of clinically relevant pancreatic cyst features—anatomic location, multiplicity, main pancreatic duct dilatation, and additional worrisome features—from radiology narratives. We independently replicated the workflow for the MedGemma models at a second institution, using locally annotated reports for fine-tuning and a separate held-out cohort for evaluation, without transferring patient data or institutionally fine-tuned model weights between centers. We also release the data-preparation, fine-tuning, and evaluation code to support replication and local adaptation.

## Results

### Study cohort

Table 1 summarizes the characteristics of the annotated cohort (3,419 reports from 2,618 patients). The cohort had a mean age of 65.7 years. A cyst smaller than 1 cm was recorded in 39.0% of reports, main pancreatic duct dilatation was present in 7.4%, and at least one worrisome feature was present in 17.7%. Several worrisome features were rare—mural nodules (0.2%), cyst-wall enhancement (0.6%), and abrupt duct change (1.1%)—underscoring the class imbalance that motivates a precision-oriented evaluation.

**Table 1.**
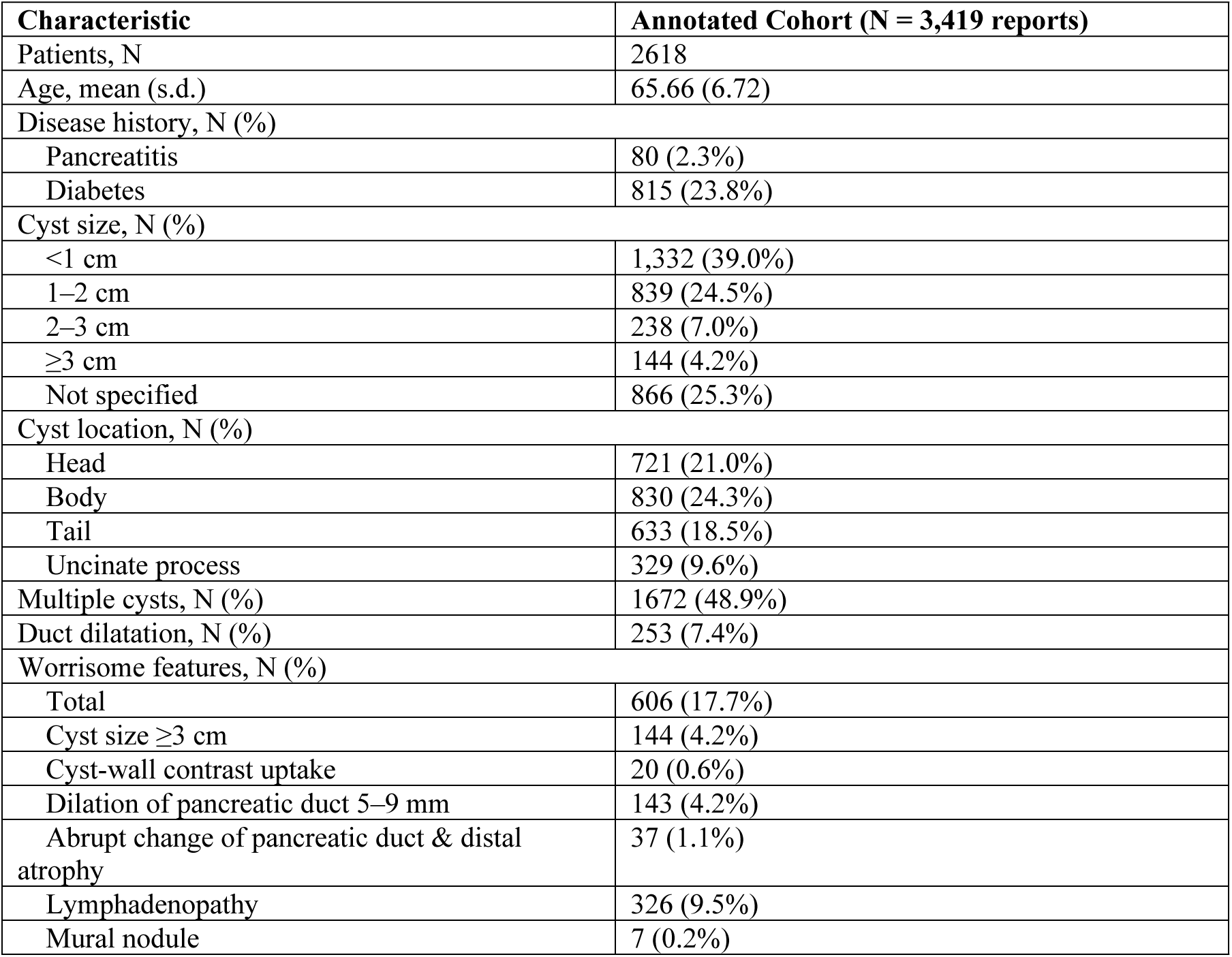
Subject characteristics of the annotated cohort at center 1. Values are N (%) unless otherwise indicated; age is mean (s.d.). Percentages are of the 3,419 annotated reports. Worrisome-feature subcategories are not mutually exclusive.

### Zero-shot extraction across models

Table 2 reports zero-shot performance for the four models on the held-out test set (3,085 reports), using MedGemma-1.5-4B as the reference for the reported principal comparisons. Per-feature recall and F1 under zero-shot prompting are provided in Tables D and E in S1 Appendix.

**Table 2.** Zero-shot extraction performance across models. Each model was evaluated with the zero-shot prompt on the held-out test set (3,085 reports). Cells show percentage (95% CI); cyst size is exact-match accuracy on 2,312 size-present reports and categorical features are PPV. Intervals are Wilson score intervals, except for cyst location, which is a per-report PPV with a patient-level bootstrap percentile interval (see Methods). MedGemma-1.5-4B is the reference for the reported principal comparisons; *P* values beneath the estimates compare each model with the reference (report-level McNemar’s test without patient-clustering adjustment for cyst size; patient-level bootstrap of the paired difference otherwise). Unparseable output was retained as error; coverage is shown in the final row. †Fewer than 50 positive reports; descriptive only.

| **Feature** | **Llama-3.1-8B** | **MedLlama-8B** | **MedGemma-1.5-4B** | **MedGemma-27B** |
|---|---|---|---|---|
| Cyst size | 51.6 (49.5–53.6)<br>*P* < 0.001 | 12.3 (11.0–13.7)<br>*P* < 0.001 | 47.8 (45.8–49.8) | 79.5 (77.8–81.1)<br>*P* < 0.001 |
| Cyst location | 61.7 (59.8–63.6)<br>*P* < 0.001 | 56.0 (52.2–59.6)<br>*P* < 0.001 | 63.8 (61.9–65.8) | 82.5 (81.1–84.1)<br>*P* < 0.001 |
| Multiple cysts | 83.6 (80.9–86.0)<br>*P* = 0.003 | 82.5 (77.0–86.8)<br>*P* = 0.072 | 86.9 (84.6–89.0) | 84.2 (82.4–85.9)<br>*P* = 0.006 |
| Duct dilatation | 69.5 (63.8–74.7)<br>*P* < 0.001 | 59.7 (48.6–70.0)<br>*P* = 0.160 | 52.5 (47.3–57.7) | 79.8 (74.4–84.2)<br>*P* < 0.001 |
| ***Worrisome features*** |  |  |  |  |
| Cyst-wall enhancement † | 14.3 (7.4–25.7) | 2.9 (0.5–14.5) | 11.8 (5.5–23.4) | 20.4 (11.5–33.6) |
| MPD dilatation 5–9 mm | 92.3 (66.7–98.6)<br>*P* < 0.001 | 66.7 (30.0–90.3)<br>*P* = 0.197 | 38.3 (29.1–48.4) | 89.4 (79.7–94.8)<br>*P* < 0.001 |
| Abrupt MPD change † | 20.0 (8.1–41.6) | 41.7 (19.3–68.0) | 20.0 (8.9–39.1) | 38.5 (17.7–64.5) |
| Lymphadenopathy | 83.9 (78.7–88.0)<br>*P* = 0.345 | 78.3 (66.4–86.9)<br>*P* = 0.442 | 82.0 (76.1–86.6) | 81.9 (76.4–86.4)<br>*P* = 0.999 |
| Mural nodule † | 9.8 (4.3–21.0) | 40.0 (11.8–76.9) | 27.3 (9.7–56.6) | 42.9 (21.4–67.4) |
| ***Output quality*** |  |  |  |  |
| Cyst size present / absent | 83.3 (81.9–84.6)<br>*P* = 0.013 | 36.1 (34.4–37.8)<br>*P* < 0.001 | 81.6 (80.2–82.9) | 88.9 (87.8–90.0)<br>*P* < 0.001 |
| Parseable output (coverage) | 99.9 (99.8–100.0)<br>*P* = 0.563 | 21.9 (20.5–23.4)<br>*P* < 0.001 | 100.0 (99.8–100.0) | 100.0 (99.9–100.0)<br>*P* = 0.322 |

Zero-shot performance varied substantially by model. MedGemma-27B had the highest cyst-size exact-match accuracy, 79.5% (95% CI, 77.8–81.1), and cyst-location PPV, 82.5% (81.1–84.1), compared with 47.8% and 63.8%, respectively, for the MedGemma-1.5-4B reference (both *P* < 0.001). Llama-3.1-8B and MedGemma-1.5-4B were similar for cyst size (51.6% and 47.8%). Common categorical features such as multiple cysts and lymphadenopathy showed narrower between-model differences. For main pancreatic duct dilatation, MedGemma-27B PPV was 79.8% (74.4–84.2) versus 52.5% (47.3–57.7) for the reference (*P* < 0.001). For MPD dilatation of 5–9 mm, MedGemma-27B PPV was 89.4% (79.7–94.8) versus 38.3% (29.1–48.4) (*P* < 0.001), although it identified fewer than half of positive reports (recall 45.4%; Table D in S1 Appendix); Llama-3.1-8B’s 92.3% PPV rested on 13 positive predictions (recall 9.2%).

Structured-output reliability also differed. MedLlama-8B produced parseable output for only 21.9% of zero-shot reports, whereas the other three models parsed at least 99.9%. Because unparseable output was retained as error, MedLlama-8B cyst-size accuracy was 12.3% across the size-present denominator, compared with 56.2% on the parseable subset. Coverage is reported in Table 2.

Performance for rare findings was low and unstable: cyst-wall enhancement PPV ranged from 2.9% to 20.4%, abrupt MPD-change PPV from 20.0% to 41.7%, and mural-nodule PPV from 9.8% to 42.9%. Each had fewer than 50 positive reports; these estimates are descriptive and were not formally compared.

### Benefit of fine-tuning and label efficiency

Table 3 contrasts in-context prompting (zero-shot, few-shot, and chain-of-thought) with fine-tuning at the 1% and 10% labeling budgets for the two MedGemma models, MedGemma-1.5-4B and MedGemma-27B, isolating the contribution of task-specific fine-tuning and the marginal value of additional labeled data.

**Table 3.** Prompting and fine-tuning performance for MedGemma-1.5-4B and MedGemma-27B on 3,085 held-out reports. All configurations used the same fixed evaluation set; the 1% training set was a subset of the 10% training set. Cells show percentage (95% CI); cyst size is exact-match accuracy on 2,312 size-present reports and categorical features are PPV. Intervals are Wilson score intervals, except for cyst location, which is a per-report PPV with a patient-level bootstrap percentile interval (see Methods). The three Holm-adjusted principal cyst-size comparisons were selected post hoc, interpreted as exploratory, and are reported in the text. †Fewer than 50 positive reports; descriptive only.

| **Feature** | **Model** | **Zero-shot** | **Few-shot** | **Chain-of-thought** | **Fine-tune 1%** | **Fine-tune 10%** |
|---|---|---|---|---|---|---|
| Cyst size | M-4B | 47.8 (45.8–49.8) | 13.8 (12.5–15.3) | 51.0 (49.0–53.0) | 64.2 (62.2–66.1) | 90.2 (88.9–91.4) |
|  | M-27B | 79.5 (77.8–81.1) | 90.2 (88.9–91.4) | 89.3 (88.0–90.5) | 87.8 (86.4–89.0) | 95.6 (94.7–96.4) |
| Cyst location | M-4B | 63.8 (61.9–65.8) | 64.9 (61.3–68.4) | 67.1 (65.1–69.0) | 75.7 (73.6–77.8) | 86.7 (85.2–88.2) |
|  | M-27B | 82.5 (81.1–84.1) | 79.6 (78.0–81.2) | 83.5 (82.0–84.9) | 85.9 (84.4–87.3) | 91.8 (90.7–92.9) |
| Multiple cysts | M-4B | 86.9 (84.6–89.0) | 87.2 (82.7–90.7) | 83.4 (80.5–86.0) | 84.9 (82.7–86.9) | 83.3 (81.4–85.0) |
|  | M-27B | 84.2 (82.4–85.9) | 86.2 (84.4–87.8) | 86.7 (84.9–88.2) | 87.2 (85.3–88.8) | 87.9 (86.3–89.4) |
| Duct dilatation | M-4B | 52.5 (47.3–57.7) | 61.8 (48.6–73.5) | 56.3 (50.9–61.5) | 70.6 (64.5–76.1) | 82.6 (76.9–87.2) |
|  | M-27B | 79.8 (74.4–84.2) | 81.5 (76.1–85.8) | 77.4 (72.1–81.9) | 79.2 (73.4–84.0) | 81.1 (75.7–85.5) |
| ***Worrisome features*** |  |  |  |  |  |  |
| Cyst-wall enhancement † | M-4B | 11.8 (5.5–23.4) | 0.0 (0.0–43.4) | 13.0 (6.1–25.7) | 20.7 (9.8–38.4) | 33.3 (9.7–70.0) |
|  | M-27B | 20.4 (11.5–33.6) | 22.0 (12.8–35.2) | 27.0 (15.4–43.0) | 23.5 (9.6–47.3) | 33.3 (9.7–70.0) |
| MPD dilatation 5–9 mm | M-4B | 38.3 (29.1–48.4) | 46.5 (32.5–61.1) | 34.8 (24.6–46.6) | 52.1 (44.6–59.5) | 75.0 (64.2–83.4) |
|  | M-27B | 89.4 (79.7–94.8) | 85.9 (75.4–92.4) | 90.3 (81.3–95.2) | 88.6 (79.0–94.1) | 91.5 (83.4–95.8) |
| Abrupt MPD change † | M-4B | 20.0 (8.9–39.1) | 0.0 (0.0–65.8) | 30.8 (12.7–57.6) | 14.8 (5.9–32.5) | 25.0 (8.9–53.2) |
|  | M-27B | 38.5 (17.7–64.5) | 33.3 (13.8–60.9) | 38.5 (17.7–64.5) | 45.5 (21.3–72.0) | 40.0 (16.8–68.7) |
| Lymphadenopathy | M-4B | 82.0 (76.1–86.6) | 80.0 (62.7–90.5) | 78.5 (67.0–86.7) | 76.4 (70.9–81.2) | 77.9 (73.0–82.1) |
|  | M-27B | 81.9 (76.4–86.4) | 81.9 (76.4–86.3) | 96.0 (80.5–99.3) | 90.9 (62.3–98.4) | 95.0 (76.4–99.1) |
| Mural nodule † | M-4B | 27.3 (9.7–56.6) | 0.0 (0.0–65.8) | 50.0 (15.0–85.0) | 16.7 (4.7–44.8) | 100.0 (20.7–100.0) |
|  | M-27B | 42.9 (21.4–67.4) | 42.9 (21.4–67.4) | 55.6 (26.7–81.1) | 57.1 (25.0–84.2) | 66.7 (20.8–93.9) |
| ***Output quality*** |  |  |  |  |  |  |
| Cyst size present / absent | M-4B | 81.6 (80.2–82.9) | 40.8 (39.1–42.5) | 84.9 (83.6–86.1) | 79.9 (78.4–81.2) | 92.9 (92.0–93.8) |
|  | M-27B | 88.9 (87.8–90.0) | 88.9 (87.8–90.0) | 93.4 (92.5–94.2) | 93.2 (92.2–94.0) | 97.0 (96.3–97.5) |
| Parseable output (coverage) | M-4B | 100.0 (99.8–100.0) | 25.0 (23.5–26.6) | 96.2 (95.5–96.8) | 100.0 (99.9–100.0) | 100.0 (99.9–100.0) |
|  | M-27B | 100.0 (99.9–100.0) | 100.0 (99.9–100.0) | 99.9 (99.7–100.0) | 99.3 (98.9–99.5) | 100.0 (99.9–100.0) |

For MedGemma-27B, 10% fine-tuning increased cyst-size accuracy to 95.6% (95% CI, 94.7–96.4) from 90.2% (88.9–91.4) with few-shot prompting, an absolute paired difference of 5.4 percentage points (95% CI, 4.1–6.7; discordant pairs 174 versus 49; Holm-adjusted report-level McNemar P < 0.001). Accuracy was also higher than with 1% fine-tuning (87.8% (86.4–89.0); difference 7.9 points; *P* < 0.001) and higher than Llama-3.1-8B at the 10% budget (89.9% (88.6–91.0); difference 5.8 points; *P* < 0.001). These were the three multiplicity-adjusted principal comparisons selected after the primary results were generated; they were post hoc and exploratory, not prespecified confirmatory analyses. The McNemar P values do not account for within-patient clustering (see Methods).

Exploratory comparisons suggested broader gains. MedGemma-27B cyst-location PPV increased from 83.5% (82.0–84.9) with the best in-context prompt to 91.8% (90.7–92.9) after 10% fine-tuning. At the 1% budget, several common categorical features already matched or exceeded the best prompt, including cyst location (85.9% (84.4–87.3)) and multiple cysts (87.2% (85.3–88.8)); this label-efficiency pattern did not extend uniformly to cyst size or rare findings. At 10%, MedGemma-27B had the highest cyst-size accuracy among the four models and the highest cyst-location PPV. For the duct features, fine-tuning mainly benefited the compact model: at the 10% budget MedGemma-1.5-4B PPV reached 82.6% (76.9–87.2) for duct dilatation and 75.0% (64.2–83.4) for MPD dilatation of 5–9 mm, from 61.8% and 46.5% with its best in-context prompt (both *P* < 0.001), whereas MedGemma-27B was already high with prompting (81.5% and 90.3%) and changed little (81.1% and 91.5%; *P* = 0.833 and 0.641), although its MPD 5–9 mm recall rose from 45.4% zero-shot to 57.7%.

In contrast, fine-tuning did not consistently improve rare findings. For MedGemma-27B, cyst-wall enhancement PPV changed from 23.5% (9.6–47.3) at the 1% budget to 33.3% (9.7–70.0) at 10%, and abrupt MPD-change PPV changed from 45.5% (21.3–72.0) to 40.0% (16.8–68.7). These descriptive estimates are based on fewer than 50 positive reports. Random patient-level sampling supplied few or no positive training examples for findings present in approximately 1% of reports, motivating targeted sampling in future work.

### Characterization of residual errors

To understand what the residual errors consist of, we classified every error made by the four models on the held-out set (exploratory, post hoc). The two low-coverage conditions failed for different reasons (Table F in S1 Appendix). Of MedLlama-8B’s 2,410 unparseable zero-shot completions, most reproduced the prompt or the report itself (1,323) or drifted into unrelated biomedical text (605), in which a passage from an unrelated article recurred verbatim across different reports; a further 281 contained the requested fields but wrote them as plain key–value lines rather than JSON. MedGemma-1.5-4B’s few-shot failures were entirely different: in all 2,314 the model opened an internal reasoning passage that consumed the whole generation budget before any answer was produced. Fine-tuning removed both behaviors, leaving at most 2 unparseable reports in any model at the 10% budget.

Cyst-size errors were traced back to the report text to establish where the predicted number came from (Table G in S1 Appendix). Of MedGemma-27B’s 143 size errors at the 10% budget, only 1 was a value that appeared nowhere in the report; 47 quoted a real measurement but the wrong one, 52 reported no cyst where the reference recorded a size, and 42 supplied a size where the reference recorded none. The dominant zero-shot error was a unit failure: across the four models 1,655 zero-shot size errors were a millimeter measurement copied into the centimeter field, which accounts for the large positive bias of zero-shot size predictions, and fine-tuning reduced these to 24. Fine-tuning also changed which measurement was mistaken: zero-shot, wrongly quoted measurements belonged to a non-pancreatic organ 654 times against 194 drawn from the pancreas, whereas after fine-tuning the ratio inverted (322 pancreatic against 48 cross-organ), indicating that the fine-tuned models had learned to remain within the correct organ and erred mainly in choosing which pancreatic lesion was dominant. Translating this into management terms, 20% of MedGemma-27B’s residual size errors would place a cyst on the opposite side of the 3 cm threshold, against 16–65% of the zero-shot errors.

Finally, a substantial share of errors was common to all four architectures (Table H in S1 Appendix): 35 of 47 abrupt-duct-change errors (74%) and 66 of 399 cyst-size errors (17%) were made by every model. Representative cases for each failure mode are given in Table I in S1 Appendix.

### External validation

On the external center 2 cohort (987 reports; characteristics in Table 4), the pipeline was replicated independently: the cohort was split by the same patient-level protocol used internally, fine-tuning used the external site’s own labeled reports at the same 1% and 10% budgets, the 889 evaluated reports were held out from fine-tuning, and no model weights were transferred between institutions. Table 5 reports extraction performance; MedGemma-1.5-4B under zero-shot prompting again served as the reference for comparison. Cyst size is exact-match accuracy over all 889 reports, in which a report without a reference size counted as correct when the model also returned no size; all other features are PPV.

**Table 4.** Characteristics of the external validation cohort at center 2. Values are N (%) unless otherwise indicated; age is mean (s.d.). Percentages are of the full external cohort of 987 patients, each contributing one report. A fixed set of 889 patients (889 reports) was held out for evaluation; the remaining 98 patients (98 reports) formed the local training pool, with nested budgets of 10 and 98 patients for 1% and 10% fine-tuning, respectively. Cyst size was not specified in 103 reports (10.4%). Worrisome-feature subcategories are not mutually exclusive; the any-of-five total excludes cyst size ≥3 cm, which is shown under cyst size.

| **Characteristic** | **External Validation Cohort (N = 987 reports)** |
|---|---|
| Female, N (%) | 561 (56.8%) |
| Age, mean (s.d.) | 69.3 (12.5) |
| Imaging study type, N (%) |  |
| CT abdomen/pelvis | 374 (37.9%) |
| MRI / MRCP | 613 (62.1%) |
| Cyst size, N (%) |  |
| <1 cm | 291 (29.5%) |
| 1–2 cm | 353 (35.8%) |
| 2–3 cm | 137 (13.9%) |
| ≥3 cm | 103 (10.4%) |
| Not specified | 103 (10.4%) |
| Cyst location, N (%) |  |
| Head | 351 (35.6%) |
| Body | 212 (21.5%) |
| Tail | 241 (24.4%) |
| Uncinate process | 88 (8.9%) |
| Multiple cysts, N (%) | 542 (54.9%) |
| Duct dilatation, N (%) | 96 (9.7%) |
| Worrisome features, N (%) |  |
| Total | 122 (12.4%) |
| Cyst-wall contrast uptake | 49 (5.0%) |
| Dilation of pancreatic duct 5–9 mm | 46 (4.7%) |
| Abrupt change of pancreatic duct caliber | 13 (1.3%) |
| Lymphadenopathy | 13 (1.3%) |
| Mural nodule | 25 (2.5%) |

**Table 5.**
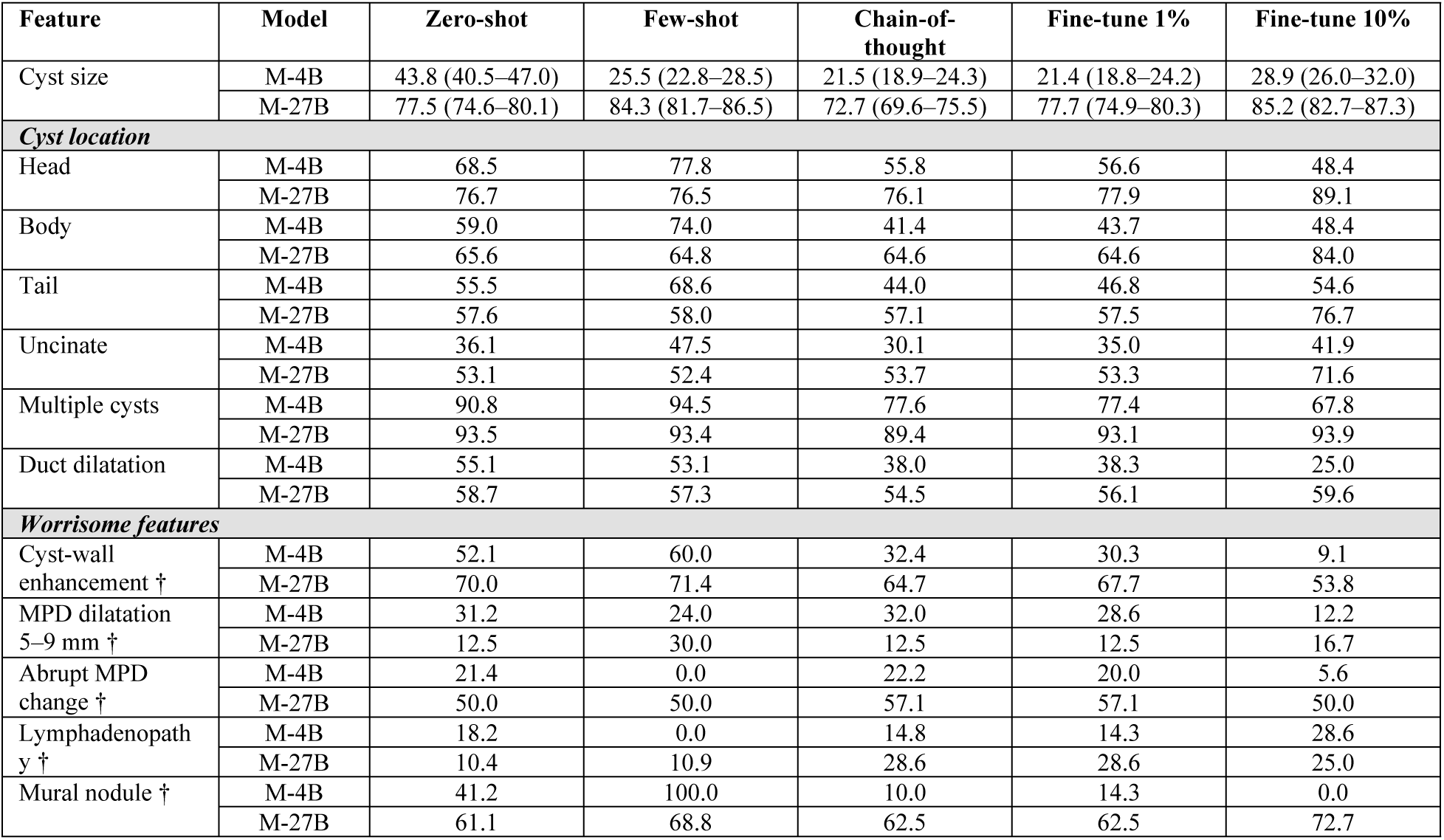
External validation performance on the center 2 cohort. MedGemma-1.5-4B (M-4B) and MedGemma-27B (M-27B) under zero-shot, few-shot, and chain-of-thought prompting versus QLoRA fine-tuning at the 1% and 10% labeling budgets, replicated independently at center 2. Each patient contributed one report. Local QLoRA training used nested subsets of 10 patients (10 reports) and 98 patients (98 reports), respectively; all configurations used the same fixed evaluation set of 889 patients (889 reports), disjoint from the training pool. Cyst size is exact-match accuracy over all 889 reports with its 95% Wilson score interval, where a report with no reference size counts as correct if the model also returned no size (Tables 2 and 3 score cyst size only on the 2,312 size-present reports); all other features are positive predictive value (PPV) as a percentage. M-4B zero-shot is the reference for every comparison, as in Table 2; the corresponding statistical comparisons (McNemar’s test for cyst size; patient-level bootstrap of the paired difference otherwise) are reported in the Results. † Fewer than 50 positive reports; estimates are unstable and interpreted descriptively.

MedGemma-27B’s results reproduced on the external cohort, and fine-tuning on locally labeled reports was what improved them. Its cyst-size accuracy was 77.5% (95% CI 74.6–80.1) zero-shot and rose to 85.2% (82.7–87.3) after fine-tuning at the 10% budget, against 43.8% (40.5–47.0) for the MedGemma-1.5-4B reference (both *P* < 0.001). The gain depended on the size of the labeling budget: at the 1% budget accuracy was 77.7%, essentially unchanged from zero-shot, and the 7.7-point improvement emerged only at 10%. Absolute accuracy was about ten percentage points below the internal all-report accuracy computed using the same rule (95.4%; 95% CI, 94.6–96.1; all 3,085 held-out reports), compared with 95.6% on the internal size-present primary endpoint. The difference between centers may reflect variation in report style and annotation practice, but the benefit of local fine-tuning was preserved. Cyst location showed the same pattern: at the 10% budget MedGemma-27B exceeded the reference at all four sites (head 89.1 vs 68.5, body 84.0 vs 59.0, tail 76.7 vs 55.5, uncinate 71.6 vs 36.1; all *P* < 0.002), and for head, body, and uncinate it did so in every configuration, whereas its advantage for the tail was significant only after fine-tuning at the 10% budget (*P* = 0.072–0.290 elsewhere). Multiple cysts remained high throughout (89.4–93.9 vs 90.8).

Rare external findings remained difficult to extract. MedGemma-27B PPV ranged from 12.5% to 30.0% for the thresholded MPD feature across configurations, from 50.0% to 57.1% for abrupt MPD change, and reached 72.7% for mural nodule after 10% fine-tuning. Each estimate rests on fewer than 50 positive reports and is interpreted descriptively without inferential significance claims.

## Discussion

In a large, physician-annotated cohort, locally deployable LLMs extracted clinically relevant pancreatic cyst features from free-text radiology reports in a single pass, and task-specific fine-tuning improved performance over in-context prompting. Medically adapted models, and the larger MedGemma-27B in particular, performed best—reaching 95.6% cyst-size accuracy and 91.8% cyst-location PPV at the 10% budget—while the compact model offered a favorable accuracy–efficiency trade-off, approaching the larger models on common features at a fraction of the compute. Notably, much of the benefit of fine-tuning was realized with only 1% of patients labeled, indicating that high-quality extraction of common features is achievable with modest annotation effort. These findings held at an independent institution: when the pipeline was replicated on 889 held-out center 2 reports, the larger model fine-tuned at the 10% budget extracted cyst size with 85.2% accuracy and led at every cyst location.

These models can be run entirely on local servers, preserving patient privacy and giving health systems control over their data. Because a single prompt yields a complete structured record, the approach is straightforward to operate at scale and supports population-health management—for example, identifying patients with cysts who have undergone cross-sectional imaging and flagging those with worrisome features for surveillance. The label efficiency of fine-tuning further lowers the barrier to deploying such systems in settings without large annotated corpora. In addition, a recent study showed that imaging features extracted from radiology reports, when combined with clinical variables, can predict future pancreatic cancer risk in patients with pancreatic cystic lesions.[21] Our LLM-based pipeline could enable systematic extraction of these image features. Linking these features to longitudinal outcomes and evaluating them in independent cohorts would help determine whether they improve the discrimination and calibration of existing risk prediction models.

External validation was designed as an independent replication: the external site applied the same prompts, models, and fine-tuning protocol to its own labeled reports, without any exchange of trained model weights between institutions. Under this design, the larger medical LLM reproduced both the ranking of methods and the benefit of fine-tuning, extracting cyst size at an accuracy about ten percentage points below internal all-report accuracy computed using the same rule while leading at every cyst location. That the entire workflow—prompts, fine-tuning recipe, and evaluation protocol—could be replicated at a second institution from the shared code alone, and reach the same conclusions, indicates that the approach can be adopted by new sites without any exchange of data or model weights. Fine-tuning did not benefit the compact model externally; the likely reason is examined below.

The most likely explanation for the compact model’s external behavior is the absolute amount of supervision available for adaptation rather than fine-tuning itself. Labeling budgets were defined as fractions of each site’s annotated cohort, so the same nominal 1% and 10% correspond to different numbers of training examples at the two institutions: internally the 1% budget comprised 26 patients (33 reports) and the 10% budget 264 patients (334 reports), whereas the external cohort is roughly a third the size of the internal cohort such that the same nominal budgets supplied only 10 and 98 reports, respectively. With so few examples, a low-rank adapter can learn the output format while acquiring little of the underlying extraction behavior and can displace competencies the base model already possessed in its zero-shot state; a 4-billion-parameter model is more exposed to this than a 27-billion-parameter one, because it has less residual capability to fall back on when adaptation is under-supervised.

By characterizing the errors, we have two observations. First, when the models did report a wrong cyst size they almost always quoted a measurement that genuinely appeared in the report rather than hallucinating a number, so the residual size error is a problem of selecting the correct lesion and is amenable to requiring the model to return the supporting sentence alongside the value. Second, some errors are the label, not the model: a substantial fraction of the remaining errors—most strikingly for abrupt duct change, where 74% of errors were shared by all four architectures—was common to models that differ in scale, family and medical pretraining, which may point to genuine ambiguity in the report or to the annotation definition rather than to any single model.

Our study has several limitations. The cohorts are not representative real-world samples because patients at both institutions were already identified as possibly having a pancreatic cyst. Rare worrisome features—mural nodules, cyst-wall enhancement, and abrupt duct change—were present in fewer than 1.1% of reports; under random patient-level sampling, our 1% and 10% training splits therefore contained very few, and sometimes no, positive examples of these features. This both limits the precision of their performance estimates and prevents fine-tuning from improving—and occasionally causes it to degrade—extraction of these classes, which likely reflects the labeling budget and class imbalance rather than a limitation of the models themselves; targeted oversampling is a natural remedy. We restricted our comparison to open-weights, locally deployable models and did not benchmark against closed-source systems, because transmitting PHI to external APIs was not permissible; consequently, the very largest models were outside our compute and governance scope. Internal McNemar P values did not account for within-patient clustering and should be interpreted cautiously. Finally, gold-standard annotation definitions may not be fully harmonized across sites, which bounds how directly external and internal figures can be compared.

Future work should focus on improving extraction of rare worrisome features through targeted sampling and determining the number of labeled reports needed for effective fine-tuning across model sizes. Prospective evaluation is also needed to establish the pipeline’s clinical utility in pancreatic cyst surveillance.

Overall, task-specific fine-tuning of locally deployable medical LLMs offers a practical approach to converting pancreatic cyst radiology reports into structured data in a single pass while keeping patient information on premises. Independent replication at a second institution reproduced the benefit of local fine-tuning for MedGemma-27B, supporting the reproducibility of the workflow. The openly shared pipeline enables institutions to adapt and evaluate the approach using their own labeled reports, providing a foundation for future studies of pancreatic cyst risk stratification and longitudinal management.

## Methods

### Study cohort and data source

The in-house dataset was obtained from Yale (hereafter referred to as in-house center 1). We included patients identified as possibly having a pancreatic cyst who underwent MRI, MRI/MRCP, or CT of the abdomen and pelvis. Patients could contribute to multiple studies across modalities, and all longitudinal examinations were retained. Two internal-medicine physicians independently reviewed and annotated the radiology reports to create a gold-standard reference, labeling dominant cyst size, cyst location, the presence of multiple cysts, main pancreatic duct dilatation, and additional worrisome features. The annotated cohort comprised 3,419 reports from 2,618 patients (Table 1). Reports shorter than 50 characters or lacking narrative text were excluded.

The external dataset was obtained from Mayo Clinic (hereafter referred to as center 2). Patient inclusion criteria were the same as for center 1 reported above. Three physicians reviewed and annotated 987 reports for external validation.

### Ethics approval

This retrospective study of existing clinical records was reviewed and approved by the Yale University Institutional Review Board, protocol 2000039654, with a waiver of informed consent because the research involved no more than minimal risk and could not practicably be carried out without the waiver. The external validation cohort was obtained under Mayo Clinic Institutional Review Board protocol 26-002242, with a waiver of informed consent because the research involved no more than minimal risk and could not practicably be carried out without the waiver.

### Target features and combined extraction schema

We framed extraction as a single structured-output task: for each report the model returns one JSON object containing all target fields at once, rather than issuing a separate query per feature. The schema comprises the dominant cyst size in centimeters (max_cyst_size_cm, numeric or null), cyst locations (a list drawn from head, body, tail, and uncinate process), and boolean flags for multiple cysts, main pancreatic duct dilatation, cyst-wall thickening or enhancement, main pancreatic duct dilatation of 5–9 mm, abrupt duct caliber change or cut-off, suspicious or enlarged lymph nodes, and mural nodules. This single-pass design reduces the number of model calls per report and yields an internally consistent record. The prompt additionally included a binary flag for any cyst larger than 3 cm; because the exact cyst size is extracted directly, all cyst-size analyses use that value and the derived flag is not reported. The full system prompt is provided in Fig A in S1 Appendix.

### Models

We evaluated four locally deployable, open-weights models. Llama-3.1-8B (meta-llama/Meta-Llama-3.1-8B-Instruct) served as a general-purpose comparator [19]. MedLlama-8B (YBXL/Med-LLaMA3-8B) is a medically adapted model at the same 8B scale, instruction-tuned on biomedical and clinical corpora, chosen to test domain adaptation while matching that size. MedGemma-27B (google/medgemma-27b-text-it) is a medical instruction-tuned model built on Gemma 3 [16, 22]. MedGemma-1.5-4B (google/medgemma-1.5-4b-it) is a smaller medical model taken as our compact reference, to assess whether a larger model and fine-tuning can improve on it at substantially lower computational cost [20]. Llama-3.1-8B, MedLlama-8B, and MedGemma-27B are text-only; MedGemma-1.5-4B is multimodal-capable and was used here for text-only extraction.

We prioritized data privacy, clinical utility, and computational feasibility. Accordingly, we (1) favored locally deployable, open-weights models so that all PHI remained on-premises; (2) included strong general-purpose and medically adapted variants to test domain adaptation for radiology-note extraction; and (3) constrained model choice to our hardware budget, excluding ultra-large or closed models and any workflow that would send PHI to third-party APIs. All experiments were run on a single NVIDIA H100 80 GB GPU.

During prompt development we additionally evaluated Llama-3.3-70B (Table C in S1 Appendix). On the development set it performed on par with MedGemma-27B—for example, identical 94.8% dominant cyst-size accuracy and closely matching cyst-location and duct-dilatation PPV—so it offered no accuracy advantage over the far smaller 27B model. Because a 70B model is also prohibitively expensive to fine-tune under our single-accelerator budget and showed no benefit over MedGemma-27B, we did not carry Llama-3.3-70B forward to the held-out test-set evaluation; the four models above constitute the evaluated set.

### Prompt development

Prompt development used 96 de-identified reports from 20 patients with labels for dominant cyst size, cyst location, multiple cysts, and MPD dilatation (Table A in S1 Appendix). This independent prompt-development cohort did not overlap with the center 1 or center 2 training or evaluation cohorts. Zero-shot, few-shot, and two-stage chain-of-thought pipelines were compared during development (Fig B and Table C in S1 Appendix). The two-stage pipeline first isolated pancreas-related statements and then extracted the target; if no pancreas text was returned, a regular-expression check for the term ’pancreas’ triggered use of the full report. These feature-specific experiments informed prompt design only. All headline held-out results were generated with the combined single-pass JSON prompt in Fig A in S1 Appendix. Rare findings were not represented in the 96-report development set and were not used for prompt selection.

### Parameter-efficient fine-tuning

Although medically pretrained models encode relevant domain knowledge, they are not specialized for our extraction schema, and in-context prompting alone may yield inconsistent or incomplete JSON. We therefore fine-tuned each model to the task. To keep adaptation feasible on a single accelerator—including for the 27B model—we used a parameter-efficient approach (quantized low-rank adaptation, QLoRA) that trains small low-rank adapters on top of a frozen, 4-bit-quantized base model [23, 24]. Each training example used the chat format, with a system message specifying the schema and rules, the report as the user turn, and the gold JSON as the assistant turn. Full quantization, adapter, optimization, and decoding settings are provided in Table B in S1 Appendix.

To characterize label efficiency, we used nested training budgets corresponding to approximately 1% and 10% of each institution’s full patient cohort. All reports from a given patient were confined to either the training pool or the fixed evaluation set. The 1% training set was contained within the 10% training set, and all prompting and fine-tuning configurations were evaluated on the same held-out reports at each institution. Dominant cyst sizes recorded as ≤0 were treated as null rather than zero. Strategies to oversample rare worrisome features are considered in the Discussion and were not used in the primary analysis.

### Held-out evaluation set

For the center 1 cohort, we used a single patient-level partition (random seed 42) of the 2,618 patients contributing 3,419 reports. The training pool comprised 264 patients (334 reports), and the fixed evaluation set comprised 2,354 patients (3,085 reports). The 1% training budget used 26 patients (33 reports) drawn from the training pool; the 10% budget used the full training pool of 264 patients (334 reports). The 1% training set was a subset of the 10% training set. All model and prompting configurations, including fine-tuning at both budgets, were evaluated on the same 3,085 held-out reports, which were never used for prompt selection or fine-tuning. Reports from the training pool that were unused at the 1% budget remained excluded from evaluation. This fixed evaluation set enabled paired comparisons across configurations. The center 2 cohort was partitioned independently using the same design (see External validation).

### Compute environment

All models were deployed on a secure, HIPAA-compliant server equipped with NVIDIA H100 80 GB GPUs, with base weights loaded in 4-bit and distributed automatically across available devices. No report text or model output left the institutional environment; all weights were loaded from a local cache in offline mode, and no data were sent to external APIs.

### Evaluation metrics

Model completions were parsed by extracting the first complete JSON object via brace matching. For dominant cyst size, which requires reproducing a single definitive numeric value, we report accuracy (exact match after unit normalization and rounding). For categorical features (location, duct dilatation, multiple cysts, and worrisome features) we report accuracy, positive predictive value, recall, and F1, with locations additionally scored by exact set match. We emphasize PPV because, in this triage setting, the downstream cost of false positives (unnecessary follow-up imaging and consultations) is high and class imbalance can make accuracy misleading [25]; PPV captures the reliability of a model-positive flag that would trigger clinical action. Tables D and E in S1 Appendix report per-feature recall and F1 under zero-shot prompting.

### Failure-mode classification

Residual errors were classified after the principal results were generated. Unparseable completions were assigned to one mutually exclusive mechanism. Cyst-size predictions were compared with normalized report measurements and classified as missed, supplied despite an absent reference size, wrong pancreatic lesion, cross-organ measurement, organ unstated, unit or scale error, or value absent from the report. Categorical errors were counted as false positives and false negatives. These analyses were exploratory and post hoc.

### Statistics and reproducibility

The report was the unit of analysis, matching deployment, in which the model consumes one report and returns one JSON object. All models and conditions were evaluated on the identical held-out set of 3,085 reports from 2,354 patients, so every between-model and between-condition comparison was paired report by report.

Cyst-size exact-match accuracy was compared with report-level McNemar’s tests (exact binomial when the number of discordant pairs was ≤25, otherwise a continuity-corrected chi-square), reporting the discordant counts alongside each P-value. At center 1, these tests did not adjust for repeated reports within patients; at center 2, each patient contributed one report. Differences in positive predictive value, recall, and F1—whose denominators differ between conditions and are therefore not amenable to McNemar’s test—and in cyst-size presence/absence accuracy and parseable-output rate were assessed with a patient-level bootstrap of the paired difference: patients were resampled with replacement 10,000 times, both conditions were scored on each resample, and the 95% CI is the 2.5th–97.5th percentile interval of the resampled differences. The approximate two-sided P value was obtained from a normal approximation to this bootstrap distribution, *P* = 2[1 − Φ(|*m*|/*s*)], where *m* and *s* are the mean and standard deviation of the resampled differences and Φ is the standard normal cumulative distribution function. The same bootstrap supplied the 95% CIs for paired differences in cyst-size accuracy. Cyst-location PPV was computed per report as the proportion of model-predicted locations (head, body, tail, uncinate process) that matched the reference standard, averaged over reports in which the model predicted at least one location; it is therefore a per-report (sample-averaged) PPV, not a macro-average over the four locations. Because it is a mean of per-report ratios rather than a binomial proportion, its 95% CI is a patient-level bootstrap percentile interval; all other proportions are reported with 95% Wilson score intervals.

At center 1, some patients contributed multiple reports (mean 1.31, maximum 8). The patient-level bootstrap described above was used for paired-difference and cyst-location PPV intervals; proportions otherwise summarized with Wilson intervals were also assessed with patient-resampled intervals as a sensitivity analysis. The intraclass correlation of the gold labels ranged from 0.40 to 0.66 across the formally analyzed features, corresponding to design effects of 1.27–1.44 (standard-error inflation ≤20%). These resampling analyses did not adjust the report-level McNemar P values, and gold-label correlations alone do not validate those P values.

After inspecting the primary results, three principal comparisons were selected post hoc and treated as exploratory, each with cyst-size exact-match accuracy as the endpoint: fine-tuning at the 10% budget versus few-shot prompting and the 10% versus the 1% budget (both for MedGemma-27B), and MedGemma-27B versus the Llama-3.1-8B baseline at the 10% budget. Holm’s method was applied only to this family of three tests; all other comparisons are exploratory and reported without multiplicity adjustment. Features with fewer than 50 positive reports in the held-out set—mural nodule, cyst-wall enhancement, and abrupt duct change—were not formally compared, and their estimates are shown with intervals and interpreted descriptively.

Predictions that could not be parsed into valid JSON, or that lacked a required field, were retained and scored as incorrect (cyst size) or as a negative prediction (categorical features) rather than excluded, so that a model that failed to produce usable output was not rewarded with a smaller denominator. For the center 1 primary cyst-size endpoint, accuracy used the fixed denominator of 2,312 reports with a recorded reference size.

Reports without a reference size were excluded from this endpoint but remained eligible for categorical, size-presence, and error analyses. Center 2 cyst-size accuracy is defined under External validation. The parseable-output rate (coverage) is reported beside every performance figure, because a high PPV obtained on low coverage reflects a narrowed denominator rather than better extraction. As a sensitivity analysis we also computed the earlier skip-based metrics that excluded unparseable output; these inflated apparent performance for the low-coverage conditions (for example, MedLlama-8B zero-shot cyst-size accuracy 56.2% on 507 parseable reports versus 12.3% across the size-present evaluation reports) but did not change the ranking among the high-coverage conditions.

The gold standard was formed by consensus between two internal-medicine physicians. Analyses used Python 3.13 with NumPy 2.4.4, pandas 3.0.2, and SciPy 1.17.0; the bootstrap was seeded for reproducibility, and all tests were two-sided at α = 0.05. This analysis plan was specified after the primary results were generated and is not a pre-registration. *P* values below 0.001 are reported as *P* < 0.001 in the text and tables.

### External validation

To assess generalizability, we independently replicated the extraction pipeline at center 2 using 987 annotated reports from 987 patients, each contributing one report, with the same gold-standard schema. We reserved a fixed evaluation set of 889 patients (889 reports); the remaining 98 patients (98 reports) formed the local training pool. The nested 1% and 10% training budgets were defined relative to the full center 2 cohort and comprised 10 patients (10 reports) and 98 patients (98 reports), respectively. The 10-patient training set was contained within the 98-patient training set. All five configurations—zero-shot, few-shot, and chain-of-thought prompting, and QLoRA fine-tuning at both budgets—were evaluated on the same 889 held-out patients. Training-pool reports were excluded from evaluation under both budgets. Fine-tuning used center 2’s own labeled training reports, with no transfer of center 1-trained adapters or other trained model weights. MedGemma-1.5-4B and MedGemma-27B were evaluated using the same prompts and hyperparameters as at center 1. Cohort characteristics are summarized in Table 4 and extraction performance in Table 5. As in the internal analysis, MedGemma-1.5-4B under zero-shot prompting served as the reference for every external comparison. Center 2 cyst-size accuracy was computed over all 889 held-out reports: a report counted as correct when the extracted size matched the reference exactly or when neither the reference nor the model gave a size. This differs from the center 1 primary endpoint, which is restricted to the 2,312 reports with a reference size; for the comparison between institutions only, center 1 accuracy was recomputed under the same rule over all 3,085 held-out reports.

### Code availability

The underlying code for this study, comprising the complete data-preparation, QLoRA fine-tuning, and evaluation pipeline, is available at Github: github.com/jiayangz/Pancreatic_Cyst_Report_Management.

## Data Availability

The radiology reports used in this paper cannot be shared publicly due to legal reasons (it would compromise patient confidentiality). Data are available from the Yale Joint Data Analytics Team (JDAT) (contact) and the Mayo Clinic Institutional Review Board (contact) for researchers who meet the criteria for access to confidential data. The analysis code is available at https://github.com/jiayangz/Pancreatic_Cyst_Report_Management.

## Author contributions

J.Z. implemented the extraction pipeline, performed the fine-tuning experiments and statistical analysis, and drafted the manuscript. K.S. and K.H. annotated the radiology reports and established the gold standard. T.S., M.A., and K.M. annotated the external validation dataset. J.F. and V.C. provided clinical guidance on pancreatic cyst management and revised the manuscript. S.R. and A.M. organized the prompt development dataset and the initial prompt. D.S., S.M., and J.O. conceived and supervised the study and revised the manuscript. All authors read and approved the final manuscript.

## Supporting information

**S1 Appendix.** Cohort partitions, extraction prompts, and supplementary analyses.

## S1 Appendix

Fine-tuned local medical large language models for extracting clinically relevant features in pancreatic cyst management

*Figs A–B and Tables A–I referenced in the main manuscript. Tables F–I support the section “Characterization of residual errors.” All analyses reported here are exploratory and post hoc; they carry no multiplicity adjustment and none was pre-specified*.

### Data cohorts and partitions

The independent prompt-development cohort comprised 96 reports from 20 patients and did not overlap with the center 1 or center 2 training or evaluation cohorts. Fig B and Tables A and C describe prompt development; these reports were not used for LoRA training.

The center 1 cohort comprised 3,419 reports from 2,618 patients. The 1% training set contained 26 patients (33 reports) and was a subset of the 10% training set of 264 patients (334 reports). All configurations used the same fixed evaluation set of 2,354 patients (3,085 reports). Tables D–I use this center 1 evaluation set, with the endpoint-specific denominators stated in each caption.

The center 2 cohort comprised 987 patients, each contributing one report. Local fine-tuning used nested training sets of 10 patients (10 reports) and 98 patients (98 reports); all configurations used the same fixed evaluation set of 889 patients (889 reports). Fine-tuning used center 2 data without transfer of center 1-trained adapters. Performance at center 2 is reported in Table 5 of the main manuscript. Center 2 cyst-size accuracy in Table 5 counts a report without a reference size as correct when the model also returned no size, unlike the center 1 endpoint, which is scored only on reports with a reference size.

At both institutions, the nominal 1% and 10% budgets refer to approximately 1% and 10% of the full patient cohort. Patients in the training pool were excluded from evaluation under both budgets, including those not used for 1% fine-tuning. All reports from a patient remained within the same partition.

**Fig A.**
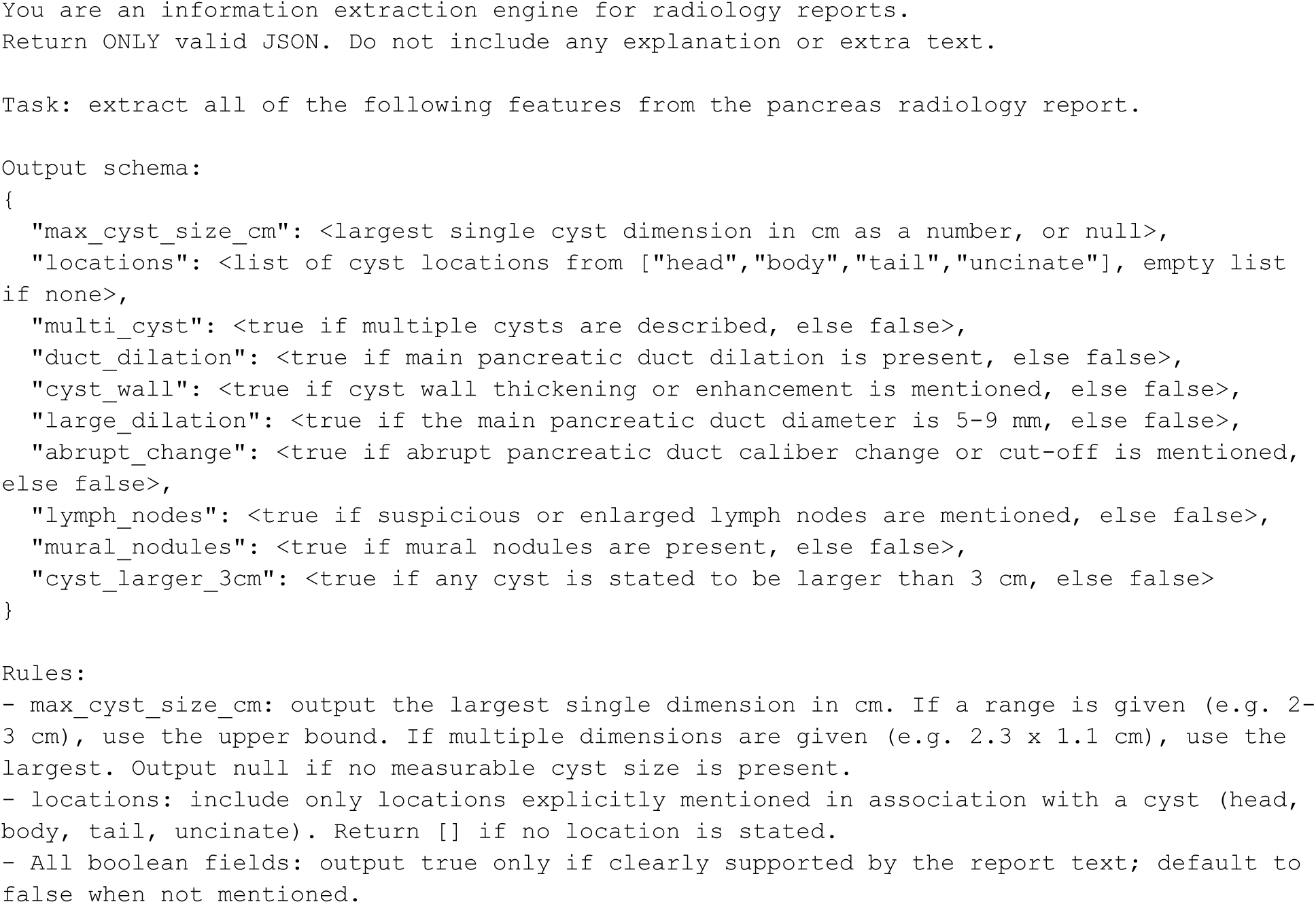
Combined single-pass extraction prompt. We used a single system prompt instructing the model to act as an information-extraction engine and to return only a valid JSON object conforming to the schema shown; the report text was supplied as the user turn. For few-shot prompting, a small number of representative report→JSON examples were prepended to the report.

**Fig B.**
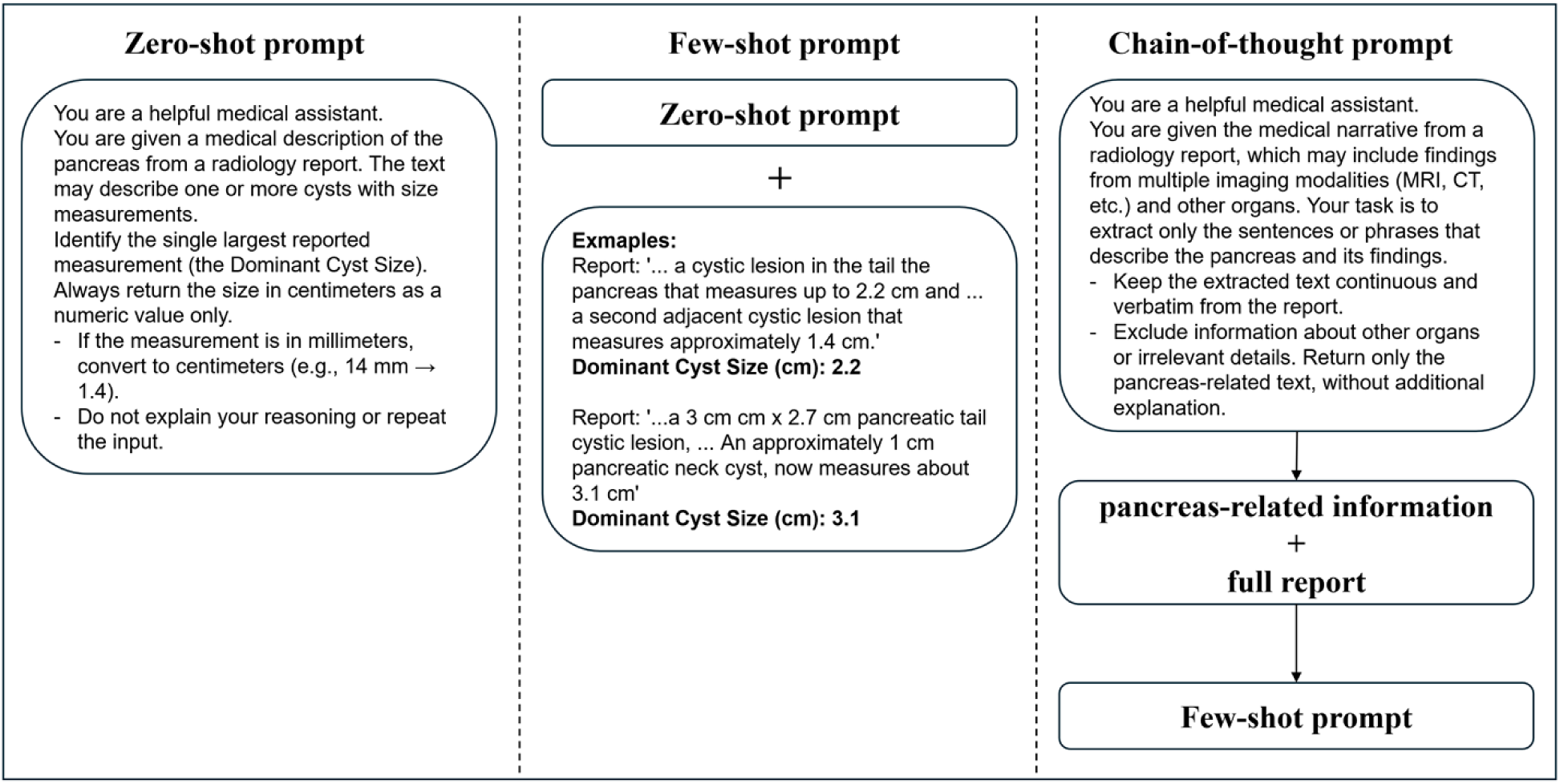
Prompt Pipelines. Example pipelines of the zero-shot, few-shot, and chain-of-thought prompts used in the independent prompt-development cohort for dominant cyst-size extraction. These feature-specific development pipelines are distinct from the combined single-pass JSON extraction used for the held-out analyses.

**Table A.** Subject characteristics of the prompt-development set. Values are N (%) of the 96 reports from 20 patients in the independent prompt-development cohort. This cohort did not overlap with either institution’s training or evaluation cohorts. One report lacked a recorded cyst size, so the two size categories sum to 95 reports. Cyst locations are not mutually exclusive.

| **Characteristic** | **Development Set (N = 96)** |
|---|---|
| Imaging study type, N (%) |  |
| CT abdomen/pelvis | 8 (8.3%) |
| MRI abdomen/pelvis | 88 (91.7%) |
| Cyst size, N (%) |  |
| <1 cm | 22 (22.9%) |
| ≥1 cm | 73 (76.0%) |
| Cyst location, N (%) |  |
| Head | 25 (26.0%) |
| Body | 37 (38.5%) |
| Tail | 23 (24.0%) |
| Uncinate process | 12 (12.5%) |
| Multiple cysts, N (%) | 57 (59.4%) |
| Duct dilatation, N (%) | 9 (9.4%) |

**Table B.**
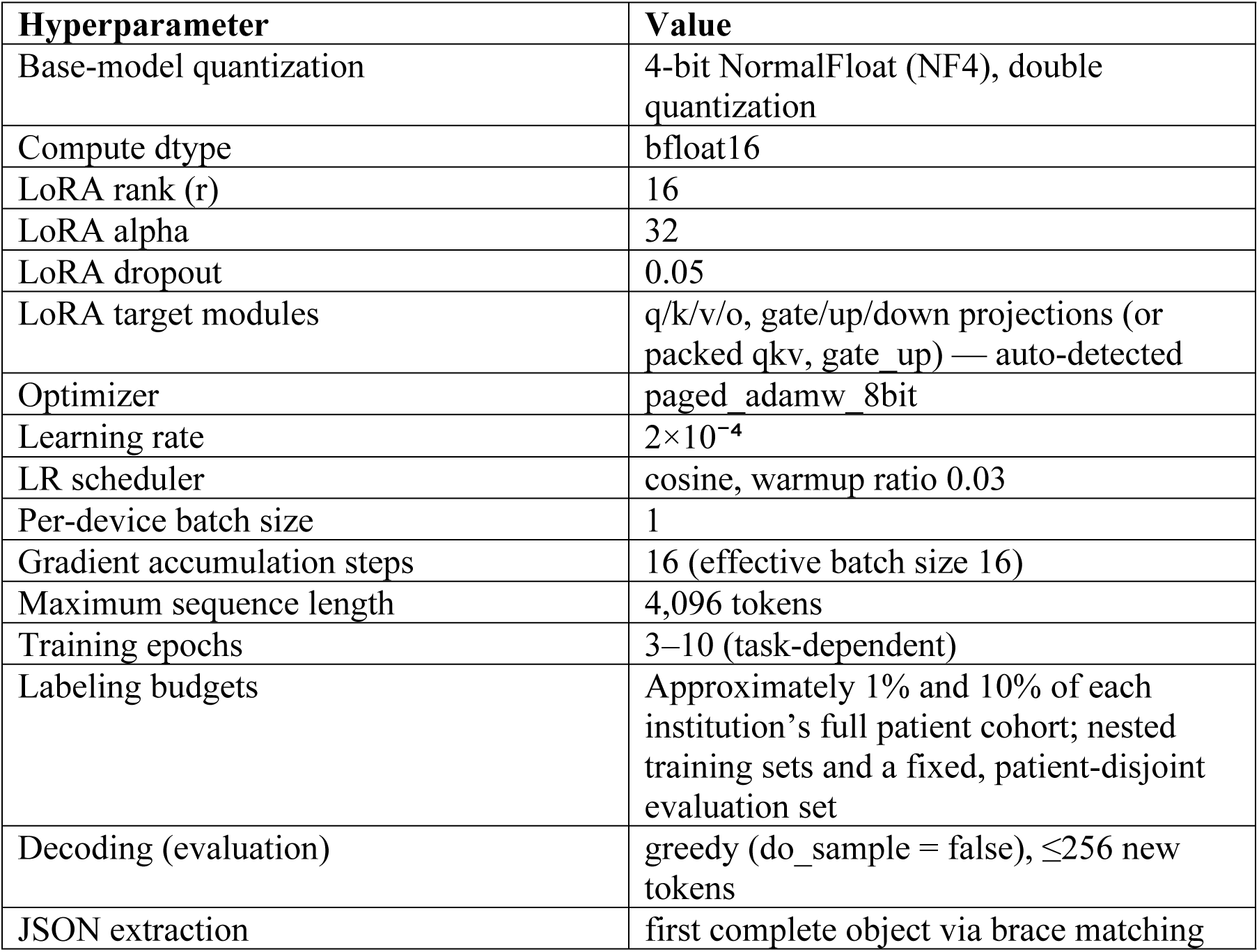
Fine-tuning Parameters. Quantization, low-rank adaptation, and optimization settings used for fine-tuning all models.

| **Hyperparameter** | **Value** |
|---|---|
| Base-model quantization | 4-bit NormalFloat (NF4), double quantization |
| Compute dtype | bfloat16 |
| LoRA rank (r) | 16 |
| LoRA alpha | 32 |
| LoRA dropout | 0.05 |
| LoRA target modules | q/k/v/o, gate/up/down projections (or packed qkv, gate_up) — auto-detected |
| Optimizer | paged_adamw_8bit |
| Learning rate | 2×10<sup>−4</sup> |
| LR scheduler | cosine, warmup ratio 0.03 |
| Per-device batch size | 1 |
| Gradient accumulation steps | 16 (effective batch size 16) |
| Maximum sequence length | 4,096 tokens |
| Training epochs | 3–10 (task-dependent) |
| Labeling budgets | Approximately 1% and 10% of each institution’s full patient cohort; nested training sets and a fixed, patient-disjoint evaluation set |
| Decoding (evaluation) | greedy (do_sample = false), ≤256 new tokens |
| JSON extraction | first complete object via brace matching |

**Table C.** Prompt Development Results. Prompt-engineering ablation on the development set with five LLMs (L-8B = Llama-3.1-8B, L-70B = Llama-3.3-70B, M-8B = MedLlama-8B, M-4B = MedGemma-1.5-4B, M-27B = MedGemma-27B; N = 96 reports from 20 patients in the independent prompt-development cohort). Values are percentages with 95% Wilson score confidence intervals in parentheses. Cyst size is exact-match accuracy against the annotated dominant cyst size using all 96 reports for every condition, including the report without a reference size; matching null values are correct and null/numeric mismatches are incorrect. All other rows are positive predictive value; the denominator is the number of reports in which the model predicted the feature as present and therefore varies by cell (range 5–72), which is why intervals differ markedly in width between cells. Cyst location is reported separately for each site (head, body, tail, uncinate process) as a conventional PPV, unlike the single per-report cyst-location PPV in main Tables 2 and 3. For categorical PPV, only available positive predictions enter the denominator; unparseable completions provide no positive predictions. Parsing coverage was 96/96 reports for all conditions except MedGemma-1.5-4B few-shot (91/96) and chain-of-thought (83/96). The 96 development reports derive from only 20 patients; accounting for within-patient correlation the effective sample size is approximately 21–37 depending on the feature, so these intervals are optimistically narrow and the table is reported as descriptive, without hypothesis tests. L = Llama-3.1-8B / Llama-3.3-70B; M = MedLlama-8B / MedGemma-1.5-4B / MedGemma-27B; CoT = chain-of-thought.

| **Feature** | **L-8B** |  |  | **L-70B** |  |  | **M-8B** |  |  | **M-4B** |  |  | **M-27B** |  |  |
|  | **Zero-shot** | **Few-shot** | **CoT** | **Zero-shot** | **Few-shot** | **CoT** | **Zero-shot** | **Few-shot** | **CoT** | **Zero-shot** | **Few-shot** | **CoT** | **Zero-shot** | **Few-shot** | **CoT** |
|---|---|---|---|---|---|---|---|---|---|---|---|---|---|---|---|
| Cyst size | 76.0 (66.6–83.5) | 82.3 (73.5–88.6) | 84.4 (75.8–90.3) | 94.8 (88.4–97.8) | 94.8 (88.4–97.8) | 94.8 (88.4–97.8) | 76.0 (66.6–83.5) | 76.0 (66.6–83.5) | 75.0 (65.5–82.6) | 78.1 (68.9–85.2) | 75.0 (65.5–82.6) | 61.5 (51.5–70.6) | 94.8 (88.4–97.8) | 94.8 (88.4–97.8) | 93.8 (87.0–97.1) |
| Cyst location: Head | 85.7 (68.5–94.3) | 88.9 (71.9–96.1) | 88.9 (71.9–96.1) | 88.9 (71.9–96.1) | 88.9 (71.9–96.1) | 88.9 (71.9–96.1) | 62.9 (46.3–76.8) | 78.6 (60.5–89.8) | 81.5 (63.3–91.8) | 64.9 (48.8–78.2) | 76.7 (59.1–88.2) | 76.0 (56.6–88.5) | 88.9 (71.9–96.1) | 88.9 (71.9–96.1) | 88.9 (71.9–96.1) |
| Cyst location: Body | 94.6 (82.3–98.5) | 97.2 (85.8–99.5) | 97.2 (85.8–99.5) | 97.2 (85.8–99.5) | 97.2 (85.8–99.5) | 97.2 (85.8–99.5) | 82.5 (68.1–91.3) | 94.1 (80.9–98.4) | 97.2 (85.8–99.5) | 77.8 (63.7–87.5) | 84.6 (70.3–92.8) | 82.4 (66.5–91.7) | 97.2 (85.8–99.5) | 97.2 (85.8–99.5) | 97.2 (85.8–99.5) |
| Cyst location: Tail | 83.3 (64.1–93.3) | 83.3 (64.1–93.3) | 80.0 (60.9–91.1) | 76.9 (57.9–89.0) | 80.0 (60.9–91.1) | 76.9 (57.9–89.0) | 69.2 (50.0–83.5) | 84.2 (62.4–94.5) | 90.0 (69.9–97.2) | 61.8 (45.0–76.1) | 77.8 (59.2–89.4) | 79.2 (59.5–90.8) | 83.3 (64.1–93.3) | 80.0 (60.9–91.1) | 80.0 (60.9–91.1) |
| Cyst location: Uncinate process | 85.7 (60.1–96.0) | 85.7 (60.1–96.0) | 85.7 (60.1–96.0) | 85.7 (60.1–96.0) | 85.7 (60.1–96.0) | 92.3 (66.7–98.6) | 57.1 (36.5–75.5) | 80.0 (54.8–93.0) | 100.0 (75.8–100.0) | 44.4 (27.6–62.7) | 61.1 (38.6–79.7) | 73.3 (48.0–89.1) | 85.7 (60.1–96.0) | 85.7 (60.1–96.0) | 85.7 (60.1–96.0) |
| Duct dilatation | 85.7 (48.7–97.4) | 85.7 (48.7–97.4) | 83.3 (43.6–97.0) | 83.3 (43.6–97.0) | 83.3 (43.6–97.0) | 85.7 (48.7–97.4) | 80.0 (49.0–94.3) | 80.0 (49.0–94.3) | 77.8 (45.3–93.7) | 83.3 (43.6–97.0) | 100.0 (56.6–100.0) | 80.0 (37.6–96.4) | 85.7 (48.7–97.4) | 87.5 (52.9–97.8) | 85.7 (48.7–97.4) |
| Multiple cysts | 77.1 (63.5–86.7) | 80.0 (67.6–88.4) | 78.3 (66.4–86.9) | 82.6 (72.0–89.8) | 81.2 (70.4–88.6) | 82.4 (71.6–89.6) | 84.4 (73.6–91.3) | 81.2 (70.4–88.6) | 78.9 (68.0–86.8) | 73.9 (59.7–84.4) | 81.1 (68.6–89.4) | 80.0 (67.0–88.8) | 81.2 (70.4–88.6) | 78.9 (68.0–86.8) | 79.2 (68.4–86.9) |

**Table D.**
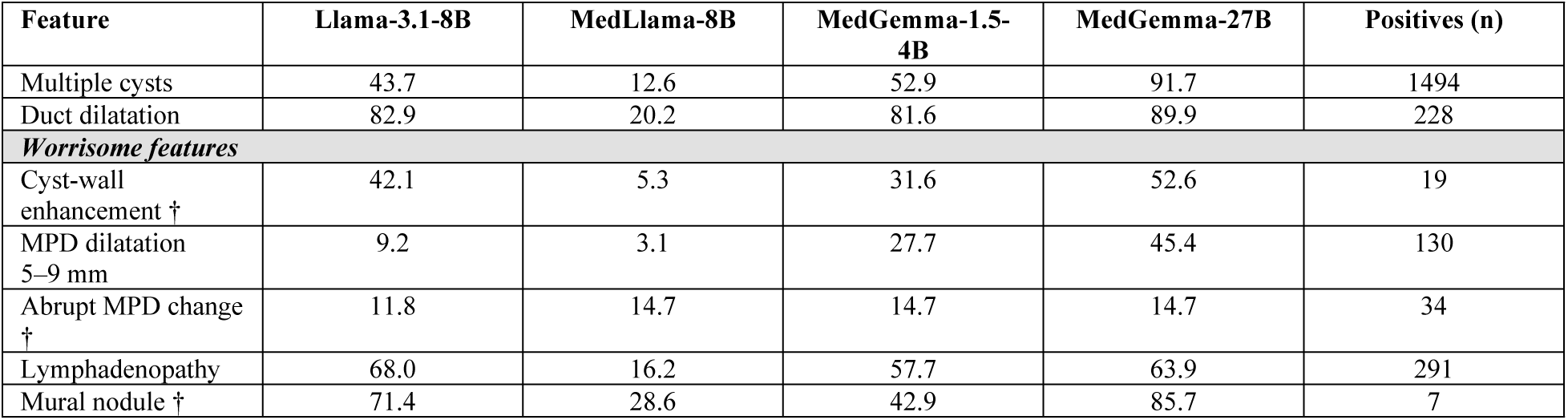
Per-feature recall (sensitivity, %) under zero-shot prompting on the fixed center 1 evaluation set (3,085 reports from 2,354 patients). Recall = TP / (TP + FN); the positive count (n) is the number of gold-positive reports. Cyst-size accuracy and per-report cyst-location PPV are reported in the main manuscript and are not included in this table. Unparseable outputs were retained as negative categorical predictions. † Fewer than 50 positive reports; interpret descriptively.

| **Feature** | **Llama-3.1-8B** | **MedLlama-8B** | **MedGemma-1.5-4B** | **MedGemma-27B** | **Positives (n)** |
|---|---|---|---|---|---|
| Multiple cysts | 43.7 | 12.6 | 52.9 | 91.7 | 1494 |
| Duct dilatation | 82.9 | 20.2 | 81.6 | 89.9 | 228 |
| ***Worrisome features*** |  |  |  |  |  |
| Cyst-wall enhancement † | 42.1 | 5.3 | 31.6 | 52.6 | 19 |
| MPD dilatation 5–9 mm | 9.2 | 3.1 | 27.7 | 45.4 | 130 |
| Abrupt MPD change † | 11.8 | 14.7 | 14.7 | 14.7 | 34 |
| Lymphadenopathy | 68.0 | 16.2 | 57.7 | 63.9 | 291 |
| Mural nodule † | 71.4 | 28.6 | 42.9 | 85.7 | 7 |

**Table E.** Per-feature F1 score (%) under zero-shot prompting on the fixed center 1 evaluation set (3,085 reports from 2,354 patients). F1 is the harmonic mean of positive predictive value and recall. Positives (n) denotes the number of gold-positive reports. Cyst-size accuracy and per-report cyst-location PPV are reported in the main manuscript and are not included in this table. Unparseable outputs were retained as negative categorical predictions. † Fewer than 50 positive reports; interpret descriptively.

| **Feature** | **Llama-3.1-8B** | **MedLlama-8B** | **MedGemma-1.5-4B** | **MedGemma-27B** | **Positives (n)** |
|---|---|---|---|---|---|
| Multiple cysts | 57.4 | 21.8 | 65.8 | 87.8 | 1494 |
| Duct dilatation | 75.6 | 30.2 | 63.9 | 84.5 | 228 |
| ***Worrisome features*** |  |  |  |  |  |
| Cyst-wall enhancement † | 21.3 | 3.7 | 17.1 | 29.4 | 19 |
| MPD dilatation 5–9 mm | 16.8 | 5.9 | 32.1 | 60.2 | 130 |
| Abrupt MPD change † | 14.8 | 21.7 | 16.9 | 21.3 | 34 |
| Lymphadenopathy | 75.1 | 26.8 | 67.7 | 71.8 | 291 |
| Mural nodule † | 17.2 | 33.3 | 33.3 | 57.1 | 7 |

**Table F.**
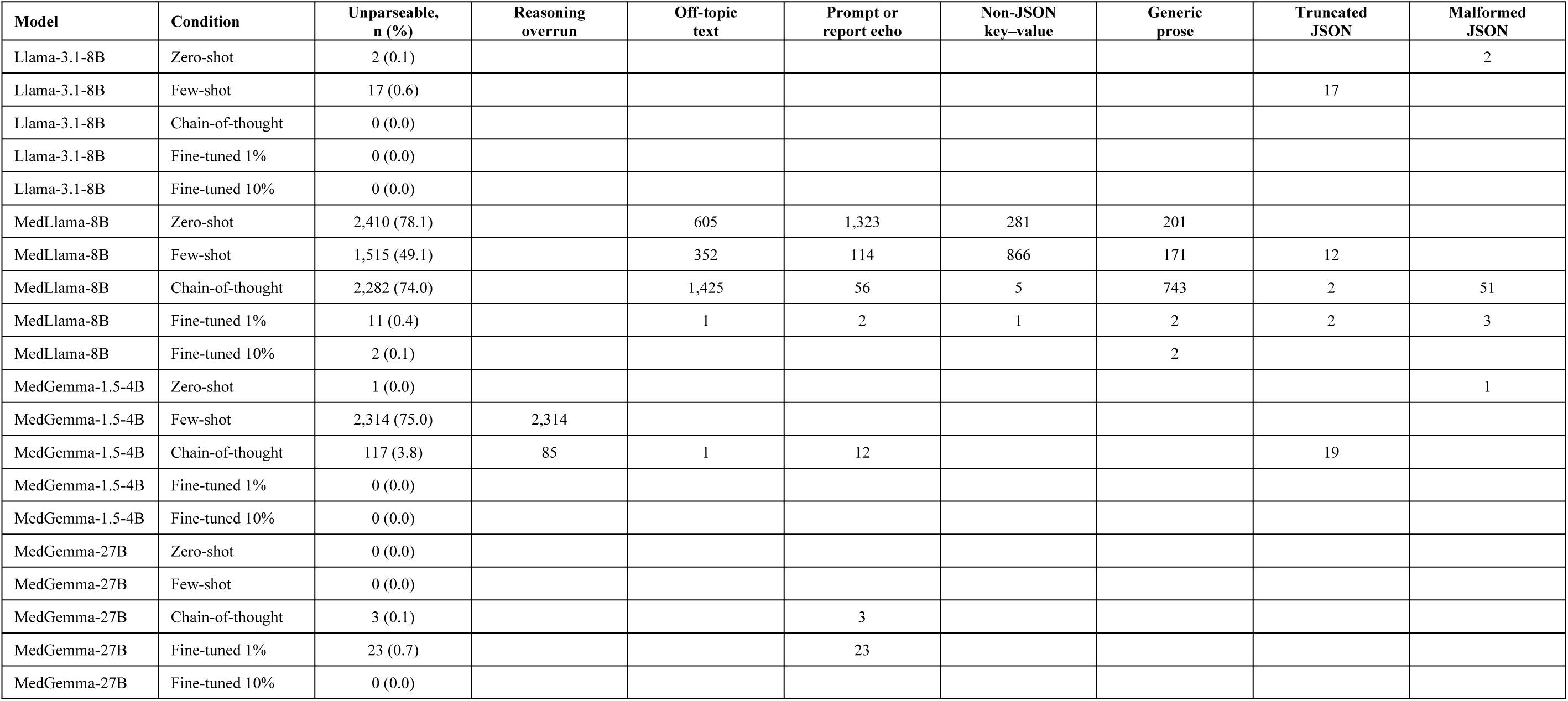
Mechanism of unparseable model output, by model and prompting condition. Counts and percentages use the same 3,085-report center 1 evaluation set for every row. Fine-tuned conditions use the nested center 1 training sets defined above. The mechanism columns are mutually exclusive and sum to the unparseable count. Reasoning overrun denotes an internal reasoning passage that consumed the generation budget before an answer was emitted; off-topic text, output unrelated to the report; prompt or report echo, reproduction of the input instead of an answer; non-JSON key–value, the requested fields written in the wrong syntax; generic prose, explanatory text without the requested structured answer; truncated, JSON cut off by the token limit; malformed, brace-balanced text that is not valid JSON. Blank cells are zero. Unparseable outputs were retained in the main evaluation: they were incorrect for the size-present cyst-size endpoint and were encoded as negative predictions for categorical features.

| **Model** | **Condition** | **Unparseable, n (%)** | **Reasoning overrun** | **Off-topic text** | **Prompt or report echo** | **Non-JSON key–value** | **Generic prose** | **Truncated JSON** | **Malformed JSON** |
|---|---|---|---|---|---|---|---|---|---|
| Llama-3.1-8B | Zero-shot | 2 (0.1) |  |  |  |  |  |  | 2 |
| Llama-3.1-8B | Few-shot | 17 (0.6) |  |  |  |  |  | 17 |  |
| Llama-3.1-8B | Chain-of-thought | 0 (0.0) |  |  |  |  |  |  |  |
| Llama-3.1-8B | Fine-tuned 1% | 0 (0.0) |  |  |  |  |  |  |  |
| Llama-3.1-8B | Fine-tuned 10% | 0 (0.0) |  |  |  |  |  |  |  |
| MedLlama-8B | Zero-shot | 2,410 (78.1) |  | 605 | 1,323 | 281 | 201 |  |  |
| MedLlama-8B | Few-shot | 1,515 (49.1) |  | 352 | 114 | 866 | 171 | 12 |  |
| MedLlama-8B | Chain-of-thought | 2,282 (74.0) |  | 1,425 | 56 | 5 | 743 | 2 | 51 |
| MedLlama-8B | Fine-tuned 1% | 11 (0.4) |  | 1 | 2 | 1 | 2 | 2 | 3 |
| MedLlama-8B | Fine-tuned 10% | 2 (0.1) |  |  |  |  | 2 |  |  |
| MedGemma-1.5-4B | Zero-shot | 1 (0.0) |  |  |  |  |  |  | 1 |
| MedGemma-1.5-4B | Few-shot | 2,314 (75.0) | 2,314 |  |  |  |  |  |  |
| MedGemma-1.5-4B | Chain-of-thought | 117 (3.8) | 85 | 1 | 12 |  |  | 19 |  |
| MedGemma-1.5-4B | Fine-tuned 1% | 0 (0.0) |  |  |  |  |  |  |  |
| MedGemma-1.5-4B | Fine-tuned 10% | 0 (0.0) |  |  |  |  |  |  |  |
| MedGemma-27B | Zero-shot | 0 (0.0) |  |  |  |  |  |  |  |
| MedGemma-27B | Few-shot | 0 (0.0) |  |  |  |  |  |  |  |
| MedGemma-27B | Chain-of-thought | 3 (0.1) |  |  | 3 |  |  |  |  |
| MedGemma-27B | Fine-tuned 1% | 23 (0.7) |  |  | 23 |  |  |  |  |
| MedGemma-27B | Fine-tuned 10% | 0 (0.0) |  |  |  |  |  |  |  |

**Table G.** Provenance of cyst-size errors under zero-shot prompting and after fine-tuning at the 10% budget. This exploratory taxonomy covers all 3,085 center 1 evaluation reports: 2,312 with a reference cyst size and 773 without one. The error count includes both errors in reports with a reference size and numeric predictions supplied when the reference contains no size. The main manuscript’s cyst-size accuracy endpoint uses the 2,312 size-present reports. Within each row, the mutually exclusive error categories sum to Size errors. The two No reference size columns distinguish whether the report-measurement matching analysis found the predicted value in the report; Value not in report applies to reports with a reference size. These categories describe the reference annotation and measurement-matching results. Missed distinguishes unparseable output from a parsed response reporting no size. The three mis-selection columns identify real report measurements quoted in error, classified by the nearest anatomic term. Unit or scale error denotes an incorrect unit, usually millimetres copied as centimetres. Crossing 3 cm counts errors with reference and prediction on opposite sides of 3 cm, including cases where one is missing and the other is at least 3 cm; its percentage denominator is the row’s Size errors count. Mean signed error is prediction minus reference, calculated only for erroneous predictions with both numeric values available. Blank cells are zero.

| **Model** | **Condition** | **Size errors** | **Missed, unparseable** | **Missed, reported none** | **No reference size, match in report** | **No reference size, no report match** | **Wrong pancreatic lesion** | **Cross-organ measurement** | **Organ not stated** | **Unit or scale error** | **Value not in report** | **Crossing 3 cm, n (%)** | **Mean signed error, cm** |
|---|---|---|---|---|---|---|---|---|---|---|---|---|---|
| Llama-3.1-8B | Zero-shot | 1,620 | 1 | 14 | 404 | 96 | 70 | 255 | 54 | 715 | 11 | 1,047 (65) | +4.29 |
| Llama-3.1-8B | Fine-tuned 10% | 300 |  | 104 | 53 | 13 | 105 | 15 | 2 | 2 | 6 | 32 (11) | -0.63 |
| MedLlama-8B | Zero-shot | 2,193 | 1,805 |  | 90 | 76 | 12 | 49 | 9 | 147 | 5 | 352 (16) | +4.40 |
| MedLlama-8B | Fine-tuned 10% | 382 |  | 73 | 86 | 84 | 95 | 13 | 3 | 13 | 15 | 38 (10) | -0.19 |
| MedGemma-1.5-4B | Zero-shot | 1,571 |  | 203 | 209 | 155 | 61 | 232 | 37 | 523 | 151 | 790 (50) | +3.94 |
| MedGemma-1.5-4B | Fine-tuned 10% | 341 |  | 103 | 85 | 30 | 83 | 14 | 3 | 8 | 15 | 40 (12) | -0.21 |
| MedGemma-27B | Zero-shot | 799 |  | 16 | 178 | 147 | 51 | 118 | 16 | 270 | 3 | 340 (43) | +3.56 |
| MedGemma-27B | Fine-tuned 10% | 143 |  | 52 | 40 | 2 | 39 | 6 | 2 | 1 | 1 | 28 (20) | +0.10 |

**Table H.** Agreement between the four models on which reports they extract incorrectly, after fine-tuning at the 10% budget. The models use the same fixed center 1 evaluation set. Cyst size is scored on the 2,312 reports with a reference size; the remaining features are scored on all 3,085 reports. Any error is the number of reports incorrect in at least one model. The one-, two-, three-, and four-model columns are mutually exclusive and sum to Any error. Shared by all 4 (%) is the all-four-model error count divided by Any error, multiplied by 100.

| **Feature** | **Reports<br>scored** | **Any<br>error** | **1<br>model** | **2<br>models** | **3<br>models** | **All 4<br>models** | **Shared by<br>all 4, %** |
|---|---|---|---|---|---|---|---|
| Cyst size | 2,312 | 399 | 200 | 90 | 43 | 66 | 17 |
| Cyst location | 3,085 | 886 | 360 | 209 | 143 | 174 | 20 |
| Multiple cysts | 3,085 | 526 | 210 | 82 | 69 | 165 | 31 |
| Duct dilatation | 3,085 | 177 | 84 | 30 | 34 | 29 | 16 |
| Cyst-wall enhancement | 3,085 | 30 | 10 | 1 | 5 | 14 | 47 |
| MPD dilatation 5–9 mm | 3,085 | 134 | 43 | 26 | 31 | 34 | 25 |
| Abrupt MPD change | 3,085 | 47 | 6 | 5 | 1 | 35 | 74 |
| Lymphadenopathy | 3,085 | 362 | 227 | 63 | 58 | 14 | 4 |
| Mural nodule | 3,085 | 12 | 5 | 2 | 1 | 4 | 33 |

**Table I.** Representative held-out reports for each failure mode. Cases are drawn from the fixed center 1 evaluation set. One report is shown per failure mode, taken from the fine-tuned 10% condition where that mode occurs there and from a prompting condition otherwise. Model output shows a raw-completion excerpt or the selected extracted value, as appropriate, shortened for display; when a completion echoed report text, the echoed content was minimized in the same manner. Report excerpts were manually limited to the minimum task-relevant pancreatic finding or confounding measurement and lightly edited for grammar. Dates and times, names, patient and accession identifiers, ages, study metadata, internal dataset indices, and series/image references were removed. Case letters are manuscript-only labels; a repeated letter denotes the same deidentified source report. In Case G, the reference annotation contains no size although the excerpt includes the predicted 1.9 cm value; this case illustrates a discrepancy with the reference and does not establish that the model invented a measurement.

| **Failure mode** | **Model and condition** | **Case** | **Model output** | **Deidentified report excerpt** |
|---|---|---|---|---|
| Off-topic text | MedLlama-8B, few-shot | A | The following report is a good example of a report that is not extractable. The report is too long and contains too much extraneous text. The report i | There are multiple subcentimeter pancreatic cysts that may represent sequelae of pancreatitis or side-branch IPMNs. |
| Reasoning overrun | MedGemma-1.5-4B, few-shot | B | <unused94>thought The user wants me to extract specific features about pancreatic cysts from a given radiology report. Here's the plan: 1. **Identify | Stable subcentimeter pancreatic cystic lesions likely represent sequelae of prior pancreatitis versus a side-branch IPMN. |
| Non-JSON key–value output | MedLlama-8B, zero-shot | B | max_cyst_size_cm: 4.3 locations: ["pancreas"] multi_cyst: true duct_dilation: false cyst_wall: false large_dilation: false abrupt_change: false lymph_ | Stable subcentimeter pancreatic cystic lesions likely represent sequelae of prior pancreatitis versus a side-branch IPMN. |
| Prompt or report echoed | MedLlama-8B, zero-shot | A | REPORT: ... There are multiple subcentimeter pancreatic cysts that may represent sequelae of pancreatitis or side-branch IPMNs. ... | There are multiple subcentimeter pancreatic cysts that may represent sequelae of pancreatitis or side-branch IPMNs. |
| Truncated JSON | Llama-3.1-8B, few-shot | C | { "max_cyst_size_cm": null, "locations": [], "multi_cyst": false, "duct_dilation": false, "cyst_wall": false, "large_dilation": false, "abrupt_change" | Subcentimeter pancreatic cystic lesions are grossly unchanged. No pancreatic ductal dilatation is seen. |
| Cross-organ measurement | Llama-3.1-8B, fine-tuned 10% | D | 1.3 cm | A 1.1 x 0.5 x 0.6 cm fluid-signal focus is seen posterior to the pancreatic head; contiguity with the ductal system is equivocal. Fluid-signal lesions in both renal lower poles suggest cysts; the larger measures up to 1.3 cm. |
| Wrong pancreatic lesion | Llama-3.1-8B, fine-tuned 10% | E | 2.9 cm | A multiseptated cystic lesion in the pancreatic body measures 5.8 x 4.0 x 5.1 cm. A dominant central cyst measures 2.9 cm. |
| Unit or scale error | Llama-3.1-8B, fine-tuned 10% | F | 0.11 cm | A cystic lesion in the pancreatic tail measures 11 mm. |
| Size supplied despite absent reference size | Llama-3.1-8B, fine-tuned 10% | G | 1.9 cm | A 1.9 cm cystic lesion in the pancreatic body is stable, likely a side-branch IPMN; a few smaller pancreatic cystic lesions are also stable. |
| Cyst missed | Llama-3.1-8B, fine-tuned 10% | H | no size returned | A few punctate sub-5 mm pancreatic cystic lesions are stable and may reflect side-branch IPMNs or sequelae of prior pancreatitis. |
| Location outside the label set | MedGemma-1.5-4B, fine-tuned 10% | I | ["neck"] | A 0.6 cm cystic lesion is present in the pancreatic neck, possibly a side-branch IPMN or sequela of pancreatitis. |
| Location too coarse | Llama-3.1-8B, zero-shot | B | ["pancreas"] | Stable subcentimeter pancreatic cystic lesions likely represent sequelae of prior pancreatitis versus a side-branch IPMN. |
| All four models incorrect | all four, fine-tuned 10% | H | {"Llama-3.1-8B": null, "MedLlama-8B": null, "MedGemma-1.5-4B": 1.3, "MedGemma-27B": nul | A few punctate sub-5 mm pancreatic cystic lesions are stable and may reflect side-branch IPMNs or sequelae of prior pancreatitis. |

## References

1. Siegel, R.L., et al., Cancer statistics, 2026. Ca, 2026. 76(1): p. e70043.

2. Vilela, A., et al., Global prevalence of pancreatic cystic lesions in the general population on magnetic resonance imaging: a systematic review and meta-analysis. Clinical Gastroenterology and Hepatology, 2024. 22(9): p. 1798–1809. e6.

3. Megibow, A.J., et al., Management of incidental pancreatic cysts: a white paper of the ACR Incidental Findings Committee. Journal of the American College of Radiology, 2017. 14(7): p. 911–923.

4. Blackford, A.L., et al., Pancreatic cancer surveillance and survival of high-risk individuals. JAMA oncology, 2024. 10(8): p. 1087–1096.

5. Mohapatra, S., S.G. Krishna, and R. Pannala, Pancreatic cystic neoplasms: translating guidelines into clinical practice. Diagnostics, 2023. 13(4): p. 749.

6. Tanaka, M., et al., Revisions of international consensus Fukuoka guidelines for the management of IPMN of the pancreas. Pancreatology, 2017. 17(5): p. 738–753.

7. Ohtsuka, T., et al., International evidence-based Kyoto guidelines for the management of intraductal papillary mucinous neoplasm of the pancreas. Pancreatology, 2024. 24(2): p. 255–270.

8. Agrawal, M., et al. Large language models are few-shot clinical information extractors. in Proceedings of the 2022 conference on empirical methods in natural language processing. 2022.

9. Singhal, K., et al., Large language models encode clinical knowledge. Nature, 2023. 620(7972): p. 172-180.

10. Adams, L.C., et al., Leveraging GPT-4 for post hoc transformation of free-text radiology reports into structured reporting: a multilingual feasibility study. Radiology, 2023. 307(4): p. e230725.

11. Bhayana, R., et al., Large language models for automated synoptic reports and resectability categorization in pancreatic cancer. Radiology, 2024. 311(3): p. e233117.

12. Yamashita, R., et al., Automated identification and measurement extraction of pancreatic cystic lesions from free-text radiology reports using natural language processing. Radiology: Artificial Intelligence, 2021. 4(2): p. e210092.

13. Zhu, Z., et al., Multimodal large language model with knowledge retrieval using flowchart embedding for forming follow-up recommendations for pancreatic cystic lesions. American Journal of Roentgenology, 2025. 225(1): p. e2532729.

14. Rasromani, E., et al., Leveraging Fine-Tuned Large Language Models for Interpretable Pancreatic Cystic Lesion Feature Extraction and Risk Categorization. American Journal of Roentgenology, 2026.

15. Huang, C., et al., Automated report-based tracking of pancreatic cysts: implications for guideline-defined growth classification. Abdominal Radiology, 2026: p. 1-13.

16. Sellergren, A., et al., Medgemma technical report. arXiv preprint arXiv:2507.05201, 2025.

17. Xie, Q., et al., Medical foundation large language models for comprehensive text analysis and beyond. NPJ digital medicine, 2025. 8(1): p. 141.

18. Klang, E., et al., A strategy for cost-effective large language model use at health system-scale. NPJ digital medicine, 2024. 7(1): p. 320.

19. Grattafiori, A., et al., The llama 3 herd of models. arXiv preprint arXiv:2407.21783, 2024.

20. Sellergren, A., et al., Medgemma 1.5 technical report. arXiv preprint arXiv:2604.05081, 2026.

21. Haj Mirzaian, A., et al., Artificial intelligence model for pancreatic cancer risk prediction in patients with pancreatic cystic lesions. npj Digital Medicine, 2026.

22. Team, G., et al. Gemma 3 Technical Report. 2025. arXiv:2503.19786 DOI: 10.48550/arXiv.2503.19786.

23. Hu, E.J., et al., Lora: Low-rank adaptation of large language models. Iclr, 2022. 1(2): p. 3.

24. Dettmers, T., et al., Qlora: Efficient finetuning of quantized llms. Advances in neural information processing systems, 2023. 36: p. 10088–10115.

25. Saito, T. and M. Rehmsmeier, The precision-recall plot is more informative than the ROC plot when evaluating binary classifiers on imbalanced datasets. PloS one, 2015. 10(3): p. e0118432.

